# Context-Aware Hematological Intelligence: III. Biological Signal and Dataset Integrity Bound the Discrimination of Thalassemia from Routine Blood Counts

**DOI:** 10.64898/2026.12.16.26370635

**Authors:** Aakash Adhya, Nilotpal Banerjee, Prathit Chatterjee

## Abstract

The performance of conventional discriminant indices and machine learning (ML) models in thalassemia screening may vary with dataset composition, population characteristics, disease phenotype and data quality. While NHANES, used in the preceding parts of this series, lacks hemoglobin fractionation and globin genotyping, available public datasets are fragmented across independently curated cohorts. We examined five datasets comprising 14,248 records: two α-thalassemia cohorts from Sri Lanka (n = 203 and 147), a population hemoglobinopathy screening cohort from India (n = 13,031), a thalassemia severity cohort from Bangladesh (n = 617), and an IDA–BTT differentiation cohort (n = 250). Following harmonization and data-integrity audits, three ML models and nine conventional discriminant indices were evaluated using CBC parameters. Performance varied across phenotypes and datasets: α-thalassemia carriers were indistinguishable from non-carriers (AUC 0.51), whereas trait separated from silent carriage (AUC 0.81); in population screening, a default-parameter classifier identified 59% of β-thalassemia carriers but only 15% of HbE carriers. Data quality also influenced model performance. These findings demonstrate that dataset size, composition, diagnostic objectives and phenotype distribution shape the behavior of ML models and discriminant indices, underscoring the need for systematic appraisal of the public thalassemia data landscape before diagnostic performance can be compared.

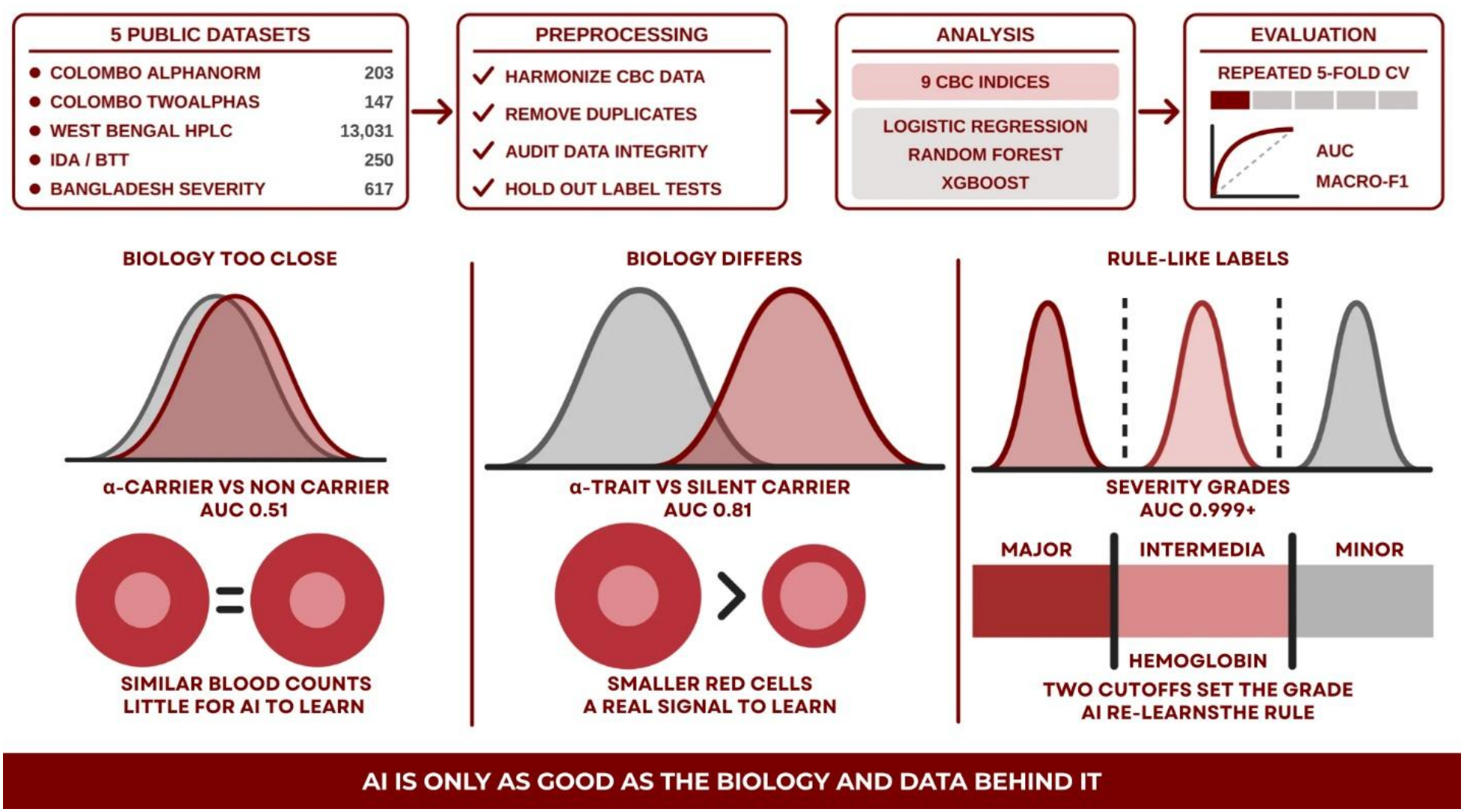

## 1. Introduction

Anemia is among the most prevalent hematological conditions in human history. Estimates from the Global Burden of Disease (GBD) study place approximately 24.3% of the world’s population, close to 1.92 billion people, as anemic in 2021, with considerable variation by age, sex, genetics and geography.^1^ Despite this epidemiological footprint, anemia is not merely a disease but rather a point of convergence for multiple mechanistically distinct pathophysiological processes, including but not limited to dietary iron deficiency, chronic inflammation, inherited globin chain abnormalities, bone marrow failure and hemolysis. Inherited hemoglobin disorders are particularly challenging because they are monogenic, prevalent in regions with limited diagnostic infrastructure, and often remain undetected due to clinically silent carrier states.^2^

Definitive diagnosis of thalassemia requires hemoglobin fractionation by high-performance liquid chromatography (HPLC) or electrophoresis, followed, when necessary, by globin gene analysis.^3^ However, these tests are costly and often inaccessible in low-resource settings. Consequently, inexpensive CBC-based discriminant indices, including Mentzer, England and Fraser, Srivastava, Shine and Lal, and RDWI (red-cell distribution width index), are widely used to distinguish β-thalassemia trait (BTT) from iron deficiency anemia (IDA), particularly in low- and middle-income countries (LMICs).^4–9^ However, their diagnostic performance varies across populations due to differences in demographics, disease prevalence, hematological profiles and laboratory analyzers.^10–12^ This has prompted interest in machine learning approaches capable of capturing complex relationships among CBC parameters.^13–15^ Nevertheless, whether increased computational complexity translates into improved diagnostic discrimination remains uncertain, particularly in individuals with mild hematological manifestations. Therefore, evaluating conventional indices and machine learning models across different clinical and hematological presentations is essential to establish their diagnostic utility and generalizability.

The present analysis completes the Context-Aware Hematological Intelligence series by extending it to inherited hemoglobin disorders. Part I showed that physiological context (inflammation, adiposity and glycemic status) alters the diagnostic value of iron biomarkers, and Part II showed that disease context, in the form of declining renal function, reorganizes the predictors, biomarker relationships and prognosis of anemia.^16,17^ Both relied on NHANES, a harmonized, nationally representative resource. NHANES, however, lacks hemoglobin fractionation and globin genotyping, so thalassemia must be studied in independently curated public datasets. This introduces a third context: the data themselves.

Here, we analyzed five publicly available datasets covering α-thalassemia carrier states, BTT versus IDA, population-level hemoglobinopathy screening and thalassemia severity grading. We examined the diagnostic information recoverable from routine CBC parameters using classical indices and machine learning classifiers, while critically assessing whether the underlying datasets were sufficiently coherent to support reliable conclusions.

## 2. Materials and Methods

### 2.1. Datasets

Five publicly available datasets were analyzed (Table 1). Two companion datasets from the Human Genetics Unit, Faculty of Medicine, Colombo, Sri Lanka, a country with a substantial thalassemia burden,^18^ describe children with α-thalassemia carrier states and their family members screened between 2016 and 2020:^19^alphanorm (n = 203; 148 α-carriers, 55 non-carriers) and twoalphas (n = 147; 105 silent carriers, 42 α-thalassemia trait). The West Bengal dataset (n = 13,031) comprises a cross-sectional HPLC-based hemoglobinopathy screening cohort with CBC parameters and HbA0, HbA2 and HbF fractions,^20^ consistent with regional CE-HPLC surveys.^21^ The Bangladesh dataset (n = 617) contains clinical, laboratory and socioeconomic variables across thalassemia severity categories. ^22^ The IDA/BTT dataset (n = 250; 205 IDA, 45 BTT) is a publicly shared dataset containing hematological parameters and corresponding diagnostic labels.^23^ All datasets were obtained from publicly accessible sources and analyzed retrospectively; no new data were collected, and ethical approval was not required for this secondary analysis.

**Table 1.** Characteristics of the five public datasets.

| **Dataset** | **Origin** | **n** | **Classes (n)** | **References** |
|---|---|---|---|---|
| Colombo alphanorm | Sri Lanka | 203 | α-carrier 148; non-carrier 55 | 19 |
| Colombo twoalphas | Sri Lanka | 147 | silent 105; trait 42 | 19 |
| West Bengal | India | 13,031 | normal 11,783; β-carrier 562; HbE carrier 546; other 140 | 20 |
| IDA/BTT | Not stated | 250 | IDA 205; BTT 45 | 23 |
| Bangladesh | Bangladesh | 617 | minor 152; intermedia 302; major 163 | 22 |

### 2.2. Harmonization and Integrity Audit

Diagnostic labels were standardized by removing whitespace and harmonizing inconsistent class encodings. Age values were converted to continuous years, and exact duplicate records were removed. Physiologically implausible values and invalid entries were treated as missing where appropriate. Potential overlap between the two Colombo datasets was assessed using matching hematological parameters and diagnostic labels. Data consistency was further evaluated by examining relationships between CBC indices and identifying discrepancies in derived hematological measurements.

### 2.3. Statistical Analysis

Continuous variables were compared between groups within each sex by Welch’s t-test. Because many parameters were tested in parallel, p-values were adjusted by the Benjamini–Hochberg procedure and reported as q-values.^24^ Pearson correlation matrices were computed within diagnostic groups in the West Bengal cohort to describe covariance structure between CBC parameters and hemoglobin fractions (Figure S1).

### 2.4. Classical Discriminant Indices

Nine indices were computed from CBC parameters using their originally published formulas and cut-offs (Table 2).^4–10,25,26^ Each index was evaluated as a fixed rule (score below the cut-off = thalassemia-like) for macro-averaged F1, sensitivity and specificity, and as a continuous score for the area under the receiver operating characteristic curve (AUC). Indices do not learn from the data, so they were evaluated on the full dataset; indices incorporating RDW were evaluated only on records with a recorded RDW.

**Table 2.** Classical discriminant indices, formulas and published cut-offs. Units: MCV fL, MCH pg, RBC ×10¹²/L, Hb g/dL, RDW %.

| **Index** | **Formula** | **Cut-off (thalassemia-like if below)** |
|---|---|---|
| **Mentzer** | MCV / RBC | 13 |
| **England and Fraser** | MCV − RBC − 5·Hb − 3.4 | 0 |
| **Srivastava** | MCH / RBC | 3.8 |
| **Shine and Lal** | MCV<sup>2</sup>·MCH / 100 | 1530 |
| **Ricerca** | RDW / RBC | 4.4 |
| **Green and King** | MCV<sup>2</sup>·RDW / (100·Hb) | 65 |
| **RDWI** | MCV·RDW / RBC | 220 |
| **Sirdah** | MCV − RBC − 3·Hb | 27 |
| **Ehsani** | MCV − 10·RBC | 15 |

### 2.5. Machine Learning

Five classification tasks were evaluated: α-carrier status, α-thalassemia subtype, IDA versus BTT, four-class hemoglobinopathy classification in West Bengal, and three-class thalassemia severity grading in Bangladesh. Predictors comprised routine CBC indices, age and sex. Diagnostic reference variables and features directly defining disease severity were excluded to minimize information leakage. Sensitivity analyses were performed using the originally available feature sets.

Logistic regression, random forest^27^ and XGBoost^28^ were evaluated using default hyperparameters, with median imputation and feature standardization where appropriate. Model performance was assessed using repeated stratified five-fold cross-validation, with AUC, macro- and weighted F1 scores, and balanced accuracy reported alongside a majority-class baseline. SHAP analysis was used to examine feature contributions in random forest models.^29^ All analyses were conducted in Python 3.13 using scikit-learn,^30^ XGBoost and SHAP; the analysis code is publicly available.

## 3. Results and Discussion

### 3.1. α-Thalassemia and the Limits of Hematological Detectability

α-Globin synthesis is governed by a duplicated gene pair (HBA1 and HBA2) on chromosome 16p13.3, and disease severity scales roughly with the number of functional α-genes lost: one deletion constitutes the silent carrier state, two the α-thalassemia trait, three HbH disease, and four deletions result in Bart’s hydrops fetalis.^31,32^ The phenotypic variability associated with α-thalassemia reflects the complex relationship between globin gene expression and the resulting imbalance in globin chain synthesis.

#### 3.1.1. Erythropoietic Compensation at Low Genotypic Burden

Loss of a single α-gene reduces α-chain output by roughly a quarter, and in most carriers the remaining genes provide sufficient compensatory output to preserve near-normal globin balance. Our data are consistent with this. Between α-carriers and non-carriers, no CBC parameter differed after correction for multiple testing in either sex (all q > 0.20), and none of the three classifiers exceeded chance (random forest AUC 0.51 (0.39–0.65); XGBoost 0.52 (0.38–0.68)). Every classical index performed at or below chance (AUC 0.40–0.50), as expected for formulas designed for BTT. Adding the HPLC fractions that the original distribution includes moved XGBoost only to AUC 0.62, underlining that the carrier signal is weak even biochemically.

Interpretation of the carrier-versus-normal comparison is limited by potential overlap between the two Colombo datasets. Although sample identifiers are unavailable, 142 records share identical values across all 15 hematological and HPLC variables in both releases. If these represent the same individuals, 38 records labeled as normal in alphanorm are classified as silent carriers or α-thalassemia trait in twoalphas, 30 and 8 respectively (see Table 1 for the dataset details). This raises the possibility of reference-group misclassification, although patient identity and the reasons for the differing classifications cannot be established. Additionally, the absence of family identifiers prevents accounting for relatedness during cross-validation. These limitations warrant caution when interpreting the carrier-versus-normal null finding.

Importantly, the silent-carrier-versus-trait comparison within twoalphas is independent of the alphanorm classifications. The observed reductions in MCV, hemoglobin, and PCV, alongside increased RDW, are consistent with the expected effects of reduced α-globin gene dosage. Their consistency across sexes and recovery by both classical indices and machine-learning models support the biological relevance of this distinction.

#### 3.1.2. Erythropoietic Decompensation in α-Thalassemia Trait

The two-deletion state halves α-chain output, and this is enough to break through compensation (Figure 1). Compared with silent carriers, women with α-thalassemia trait had lower MCV (65.6 vs 72.2 fL; q = 0.002), hemoglobin (10.6 vs 11.5 g/dL; q = 0.017) and PCV (33.1 vs 35.4%; q = 0.017), with a higher RBC count that did not survive correction (q = 0.11). Men moved in the same direction, with lower hemoglobin (11.0 vs 12.2 g/dL; q = 0.034) and PCV (q = 0.034), wider RDW (16.4 vs 14.8%; q = 0.034) and a borderline fall in MCV (q = 0.058). This is the established gene-dosage pattern of α-thalassemia. In more than 2,000 randomly sampled individuals from Vanuatu, MCV and MCH separated normal, heterozygous and homozygous α⁺ genotypes at every age from early childhood to adulthood.^33^ In a genotyped Spanish cohort, MCV, MCH and RDW each tracked the number of α-genes deleted (r = −0.67, −0.79 and 0.63).^34^ The stronger microcytic signal in women is compatible with the iron demand of reproductive life acting on a reduced globin reserve, a hypothesis that would require iron studies to test.

**Figure 1.**
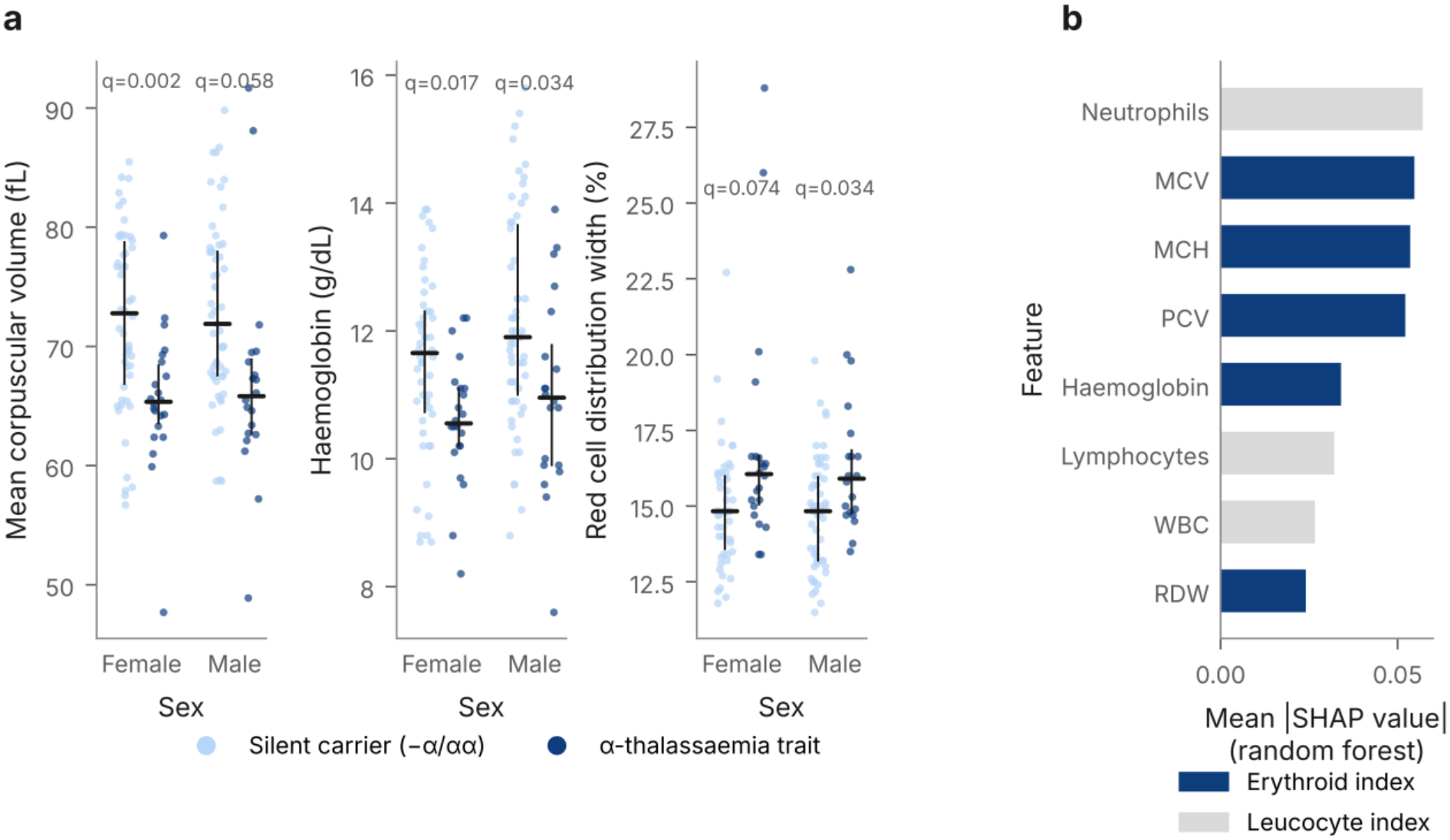
α-thalassemia trait versus silent carriage. **a**. MCV, hemoglobin and RDW by sex in silent carriers and α-thalassemia trait (Colombo, n = 147). Horizontal bars show medians, vertical lines interquartile ranges; q-values are Benjamini–Hochberg-adjusted Welch’s t-tests. **b**. Mean absolute SHAP values for the random forest classifier.

The ML analysis mirrors this biology. Random forest reached AUC 0.81 (0.68–0.94) and XGBoost 0.79 (0.59–0.94), against 0.73 (0.57–0.86) for logistic regression. SHAP attribution was carried by MCV, MCH, PCV and hemoglobin (Figure 1b), the same erythroid parameters that the genotype studies identify. The classical indices also recovered part of the signal (Mentzer AUC 0.71; Ehsani macro-F1 0.66), as expected once a second deletion pushes the phenotype toward the microcytic, relatively erythrocytotic pattern they were built to detect. The gap between indices and tree-based models is modest, and with only 42 trait cases the wide fold intervals caution against over-reading it. Neutrophil and lymphocyte counts also ranked highly, which we attribute to cohort structure (age and family sampling) rather than α-globin biology.

### 3.2. β-Thalassemia Trait versus Iron Deficiency: What Survives Harmonization

β-globin synthesis depends on only two HBB alleles, so heterozygous loss produces a stronger α/β chain imbalance than single α-gene deletion. The result is persistent microcytosis with a preserved or elevated RBC count, uniform red cell size and mild anemia. IDA, by contrast, progressively reduces both erythrocyte production and hemoglobinization, lowering the RBC count and widening the red cell size distribution. This contrast underlies the classical discriminant indices, including those built on RDW.^5–8,10,25,35^

The IDA/BTT dataset (n = 250; 205 IDA, 45 BTT) is a publicly shared dataset of hematological parameters with corresponding diagnostic labels. It has previously been used to evaluate deep-learning models for β-thalassemia detection.^36^ RDW (red-cell distribution width) and MPV (mean platelet volume) were recorded as zero in 31 and 32 of the 45 BTT records and in none of the 205 IDA records. A zero value is not physiologically possible for either variable, and its confinement to one class means it can act as a label proxy rather than a measurement. Both variables were therefore excluded, together with duplicate records and physiologically impossible values.

After harmonization, random forest reached macro-F1 0.79 (0.67–0.91) and AUC 0.86 (0.74–0.98), against a majority-class baseline of 0.45. Attribution rested almost entirely on hemoglobin and hematocrit (Figure 2a), whereas the red cell indices that classically separate BTT from IDA contributed little. Median MCV (76.2 vs 73.3 fL) and MCH (26.4 vs 26.3 pg) were comparable between BTT and IDA, and Mentzer, England and Fraser and Srivastava identified only 9–11% of BTT cases. In addition, 20–25% of IDA records deviated from the arithmetic identities of the CBC. The dataset therefore does not display the red cell profile expected of BTT relative to IDA, and because its origin and reference method are undocumented, we do not interpret the residual discrimination biologically. Its value here is methodological: it shows how a single class-confined recording convention can determine what a classifier learns.

**Figure 2.**
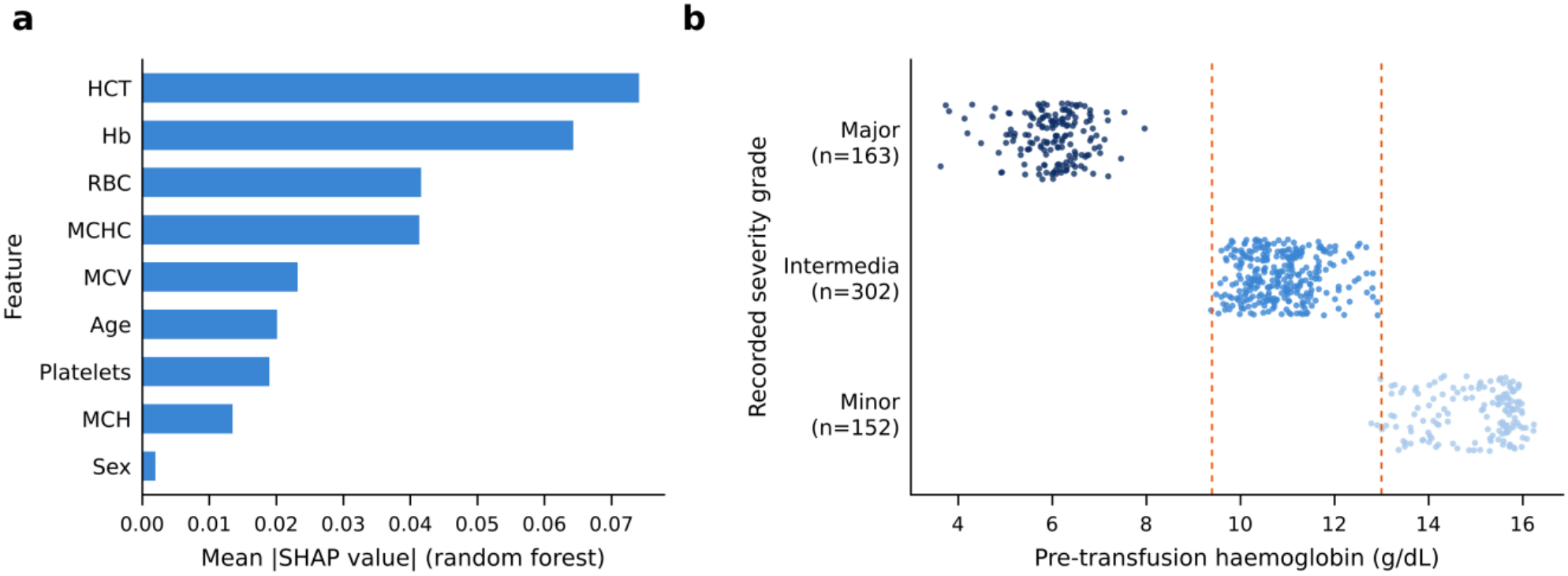
Dataset integrity. **a**. Mean absolute SHAP values for the random forest classifier on the harmonized IDA/BTT dataset (RDW and MPV excluded). **b**. Pre-transfusion hemoglobin by recorded severity grade in the Bangladesh dataset; dashed lines mark the two cut-points (9.4 and 13.0 g/dL) that reproduce 99.7% of labels.

### 3.3. Latent Erythropoietic Signatures in Population Screening

The West Bengal cohort differs from the preceding datasets because it captures multiple mechanistically distinct hemoglobinopathies within a single population framework, and because its CBC is internally coherent: fewer than 2% of records violate the MCH or MCHC identities. It is also the dataset that most closely resembles real screening: 90.4% of records are normal.

β-Thalassemia carriers showed the classical phenotype and separated almost completely from normal individuals on red cell indices. Median MCV was 67.2 vs 87.0 fL and MCH 20.2 vs 28.3 pg (δ −0.92 and −0.90 in women; −0.93 and −0.91 in men). RBC count was higher (5.1 vs 4.2 ×10¹²/L; δ 0.60 and 0.58) and RDW wider (16.4 vs 14.0%). Overall, 96.4% of carriers were microcytic, and only 34% fell within the central 95% range of normal MCV. HbE carriers moved in the same direction but by roughly half the distance: median MCV 77.6 fL and MCH 24.9 pg (δ for MCV −0.66 in women and −0.68 in men). Hemoglobin, RBC and RDW differed only weakly from normal (|δ| ≤ 0.37), and MCHC did not differ in men (q = 0.19). Every other contrast reached q < 0.001. Even so, 93% of HbE carriers lay within the central 95% range of normal MCV and 97% within that of MCH (Figure 3b), and only 7% had a Mentzer index below 13, against 50% of β-carriers. This is the expected consequence of HbE (β26 Glu→Lys) being a structural variant with only mild β⁺-thalassemic expression through a cryptic splice site.^37^ Its effect is unambiguous at the group level but too small to identify the individual carrier. A classifier run with default settings followed the same ordering, recovering β-carriers more readily than HbE carriers (Figure 3a). Its overall scores are reported in Table 3 for completeness, not as an estimate of what optimized models can achieve.

**Figure 3.**
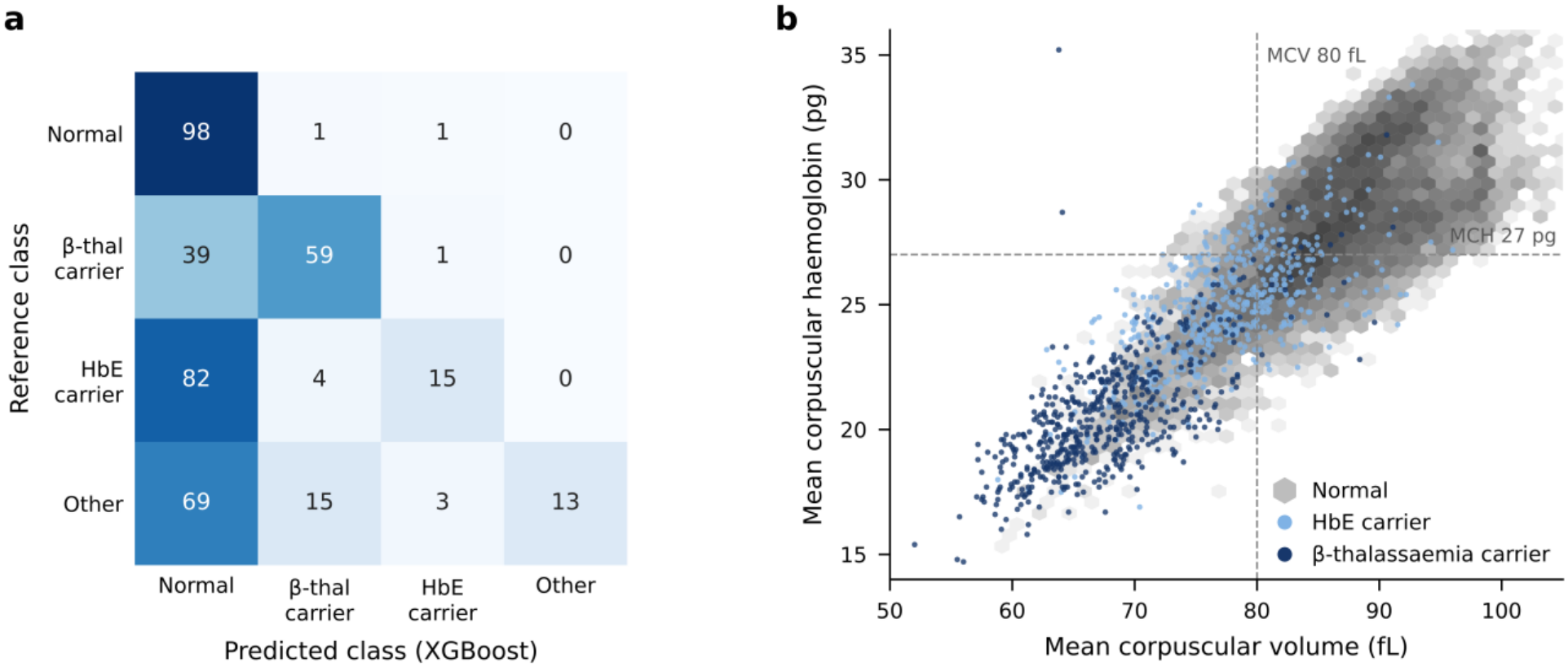
CBC-only screening in the West Bengal cohort (n = 13,031). **a**. Row-normalized confusion matrix for XGBoost under five-fold cross-validation; values are the percentage of each reference class. **b**. MCV against MCH for normal individuals (gray density), β-thalassemia carriers and HbE carriers; dashed lines mark conventional microcytosis (80 fL) and hypochromia (27 pg) thresholds.

**Table 3.** Cross-validated performance (AUC / macro-F1, mean of 25 folds) for each task, with majority-class baseline and best classical index.

| **Task** | **Logistic regression** | **Random forest** | **XGBoost** | **Baseline macro-F1** | **Best index (AUC / macro-F1)** |
|---|---|---|---|---|---|
| α-carrier vs non-carrier | 0.48 / 0.42 | 0.51 / 0.44 | 0.52 / 0.48 | 0.42 | Ricerca: 0.50 / 0.43 |
| α-trait vs silent carrier | 0.73 / 0.57 | 0.81 / 0.70 | 0.79 / 0.71 | 0.42 | Shine and Lal: 0.74 / 0.48 |
| West Bengal, 4-class | 0.86 / 0.43 | 0.86 / 0.48 | 0.88 / 0.51 | 0.24 | — |
| IDA vs BTT, harmonized | 0.85 / 0.76 | 0.86 / 0.79 | 0.82 / 0.77 | 0.45 | England and Fraser: 0.81 / 0.54 |
| Severity, CBC only | 1.00 / 1.00 | 1.00 / 1.00 | 1.00 / 1.00 | 0.22 | — |

These estimates agree with independent cohorts from outside the region. HbE heterozygotes without α⁰-thalassemia in northern Thailand (n = 1,437) had a mean MCV of 76.6 fL and MCH of 24.9 pg.^38^ β-thalassemia carriers in Sri Lanka (n = 89) had a mean MCV of 62.1 fL, MCH of 19.7 pg and RBC count of 5.3 ×10¹²/L.^39^ Against this statistical picture, a default-parameter XGBoost classifier recovered little. Its weighted F1 of 0.907 barely exceeded the 0.859 obtained by labeling every record normal, and its macro-F1 was 0.51 (0.46–0.56). It identified only 59% of β-carriers, although 96% were microcytic, and the published Shine and Lal index alone reached 96% sensitivity in the same records. It also assigned 82% of HbE carriers to the normal class. This shortfall reflects an untuned model trained on a cohort that is 90% normal, not a limit of the data. The classifier results should therefore be read as a floor, not as an estimate of what CBC-based models can achieve.

### 3.4. Thalassemia Severity: A Ceiling That Is Not a Finding

β-thalassemia presents as a clinical spectrum from minor (asymptomatic, mild microcytosis) through intermedia (moderate anemia, variable transfusion need) to major (transfusion-dependent anemia from infancy).Some separability by CBC is therefore expected. What the Bangladesh dataset shows, however, exceeds what biology allows. All three models achieved macro-F1 ≥ 0.997 and AUC ≥ 0.999 using only hemoglobin, MCV, MCH, RDW, age and sex.

The integrity audit explains this. Every hematological and treatment variable occupies non-overlapping or nearly non-overlapping ranges by grade: pre-transfusion hemoglobin 3.6–8.0 g/dL in major, 9.4–12.9 in intermedia and 12.8–16.2 in minor (Figure 2b); reticulocytes 6.0–16.9%, 2.0–4.0% and 0.5–1.5%; HbF 25–64%, 5–18% and 1–3%; ferritin 1,900–10,000, 700–1,200 and 80–190 ng/mL. Two hemoglobin cut-points alone reproduce 99.7% of labels. MCV, RDW and ferritin are recorded exclusively as integers, RDW reaches values as low as 5% in the minor group, and 15% of records imply an MCHC outside 25–40 g/dL. Real clinical cohorts do not partition this cleanly. These features are consistent with values that were generated or assigned according to grade-specific ranges rather than measured, and patterns of this kind are recognized markers of non-random data generation.^40^ We therefore treat the severity task as a positive control that defines the ceiling of the analytical pipeline, not as evidence about what the CBC can achieve, and we recommend that this dataset not be used to benchmark diagnostic models.

### 3.5. Two Kinds of Ceiling

Taken together, the five analyses describe two distinct ceilings on CBC-based thalassemia discrimination (Figure 4). The first is biological. Where the data are coherent (the Colombo trait contrast and the West Bengal screening cohort), performance tracks genotypic burden and red cell phenotype: near-chance for single α-gene deletion and HbE carriage, moderate for α-thalassemia trait, good for β-thalassemia carriage. ML adds at most a modest increment over the best classical index along this gradient, consistent with a signal that is real but bounded. The second ceiling is a property of dataset construction. Where performance approaches perfection, the audit locates the cause in a class-confined missing-value code (IDA/BTT) or in grade-wise partitioned values (Bangladesh), not in biology. These are textbook instances of shortcut learning and leakage, and they are the same failure modes that have undermined ML prediction models elsewhere in medicine.^41–45^

**Figure 4.**
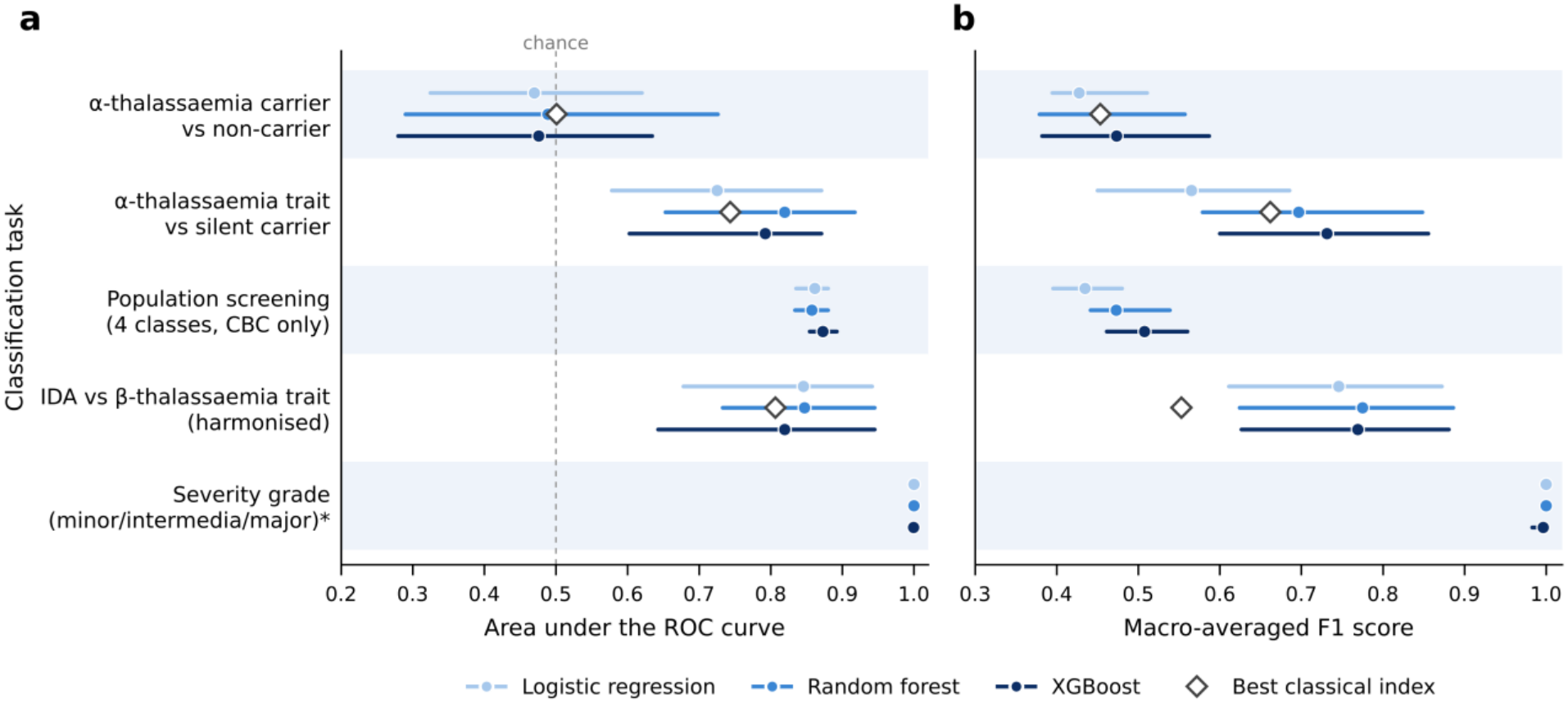
Discriminability across the thalassemia spectrum. **a**. Area under the ROC curve, and **b**. macro-averaged F1 score for logistic regression, random forest and XGBoost (default hyperparameters) across five classification tasks, ordered by expected hematological signal. Points are means and lines the 2.5th–97.5th percentile across 25 cross-validation folds. Open diamonds mark the best classical discriminant index where applicable. The IDA/BTT task is shown after exclusion of RDW and MPV, which were recorded as zero in BTT records only. The severity task is annotated as rule-generated (see Figure 2b).

This matters beyond these five datasets. Small public thalassemia datasets are increasingly reused, often without provenance documentation, as benchmarks for ever more elaborate classifiers.^36^ When a benchmark is internally inconsistent, model complexity is rewarded for discovering the inconsistency. We therefore argue for minimum standards before such data are used for model evaluation: documented provenance and analyzer; explicit missing-value codes; consistent label vocabularies across releases; reference-standard method stated per record; and a routine CBC identity audit of the kind used here, which takes minutes and requires no external data. These are modest extensions of the FAIR principles^46^ and of current reporting guidance for clinical prediction models^47^ to the specific failure modes of hematological data, and the integrity checks used here are provided as open code for that purpose.

### 3.6. Limitations

This study is a secondary analysis of public data and inherits their limitations. Molecular confirmation is unavailable for most records, and the reference standard (genotyping, HPLC or clinical grading) differs between datasets. The BTT group is small (n = 45 as distributed), and fold-to-fold variation in all small datasets is wide. Models were run with default hyperparameters by design and are not intended for clinical deployment; tuning could raise the numbers but would not change the gradient or the integrity findings. Integrity findings establish internal inconsistency, not its cause, and we make no claim about how any dataset was produced. Finally, no external validation was possible, and the West Bengal cohort, although large, is a single screening program.

## 4. Conclusion

Thalassemia screening remains a significant challenge in regions where disease prevalence is high but access to specialized diagnostic testing is limited. Across five publicly available datasets comprising more than 14,000 records, routine CBC parameters carried a real and biologically ordered signal: invisible for single α-gene deletion and largely invisible for HbE carriage, moderate for α-thalassemia trait, and good for β-thalassemia carriage. Machine learning offered at most a modest gain over classical discriminant indices and did not overcome the ceiling set by phenotype. The near-perfect performances that public thalassemia datasets can produce were, on inspection, properties of how those datasets were coded and constructed. NHANES-scale harmonization does not yet exist for the hemoglobinopathies; until it does, computational analysis of routine CBC data can offer a practical complement to existing screening strategies only if the data it learns from are audited as carefully as the models built on them. Across the three parts of this series, the same principle holds: a hematological marker, and any model built on it, can be interpreted only in light of its physiological, disease and data context.

## Supporting information

Supplementary Word File containing the supporting information, including protocols, algorithms, methods, figures, and tables.

## Data Availability

All five datasets analyzed in this study are publicly available from their original sources: the Colombo α-thalassemia datasets (Kaggle, ref 18), the West Bengal HPLC screening dataset (Kaggle, ref 19), the Bangladesh thalassemia dataset (Mendeley Data, ref 21) and the IDA/BTT dataset (GitHub, ref 22).

https://www.kaggle.com/datasets/letslive/alpha-thalassemia-dataset

https://www.kaggle.com/datasets/abhraghoshcmc/hplc-based-thalassemia-screening-data

https://data.mendeley.com/datasets/5hjc4vsbmj/1

https://github.com/mahnoor-dotcom/analyzing-thalassemia-with-ML/blob/main/IDA_BTT.csv

https://github.com/OmniHemEI/Thalassemia_classification

## Supporting Information

Supporting Information: Pearson correlation matrices of CBC parameters and hemoglobin fractions by diagnostic group in the West Bengal cohort (Figure S1) (PDF)

## Acknowledgment

AA acknowledges fellowship support from the Spandan Education and Research Foundation Charitable Trust, West Bengal, India. PC gratefully acknowledges Prof. U. Deva Priyakumar and IHub-Data, IIIT Hyderabad, for their support and encouragement. The authors sincerely recognize Ms. Rosy Banerjee for her contributions in the preparation of this work and thank Mrs. Pritha Chatterjee for her valuable assistance. AI-assisted tools were used for drafting and language editing; all research direction, analyses and interpretation are the authors’ own. The authors reviewed and edited all content and take full responsibility for the work.

## Author Contributions

PC, NB and AA conceived the project. PC supervised the project. AA undertook literature review, model constructions and analyses. AA and PC wrote the manuscript. All authors read and approved the final version.

## Declaration and Competing Interests

The authors declare no conflicts of interest.

## Data Availability

All five datasets analyzed in this study are publicly available from their original sources: the Colombo α-thalassemia datasets (Kaggle, ref 19), the West Bengal HPLC screening dataset (Kaggle, ref 20), the Bangladesh thalassemia dataset (Mendeley Data, ref 22) and the IDA/BTT dataset (GitHub, ref 23). The analysis code is openly available at https://github.com/OmniHemEI/Thalassemia_classification.

## Funding

This work received no specific grant from any funding agency in the public, commercial or not-for-profit sectors. AA was supported by a fellowship from the Spandan Education and Research Foundation Charitable Trust, West Bengal, India.

## Notes

### Competing Interest Statement

The authors have declared no competing interest.

### Summary of Updates

This version of the manuscript has been revised to incorporate the newly assigned DOI in the manuscript citation and bibliographic information, to cite the remaining papers of this back-to-back series appropriately. The DOI has been added to the relevant citation details and manuscript PDF to ensure accurate identification and referencing of the preprint. No changes have been made to the scientific content, methodology, results, interpretation, or conclusions of the manuscript. The citations with the updated DOI are as follows: (16) Adhya, A.; Banerjee, N.; Chatterjee, P. Context-Aware Hematological Intelligence: II. Disease-Mediated Remodeling of Anemia in Chronic Kidney Disease. medRxiv 2026. https://doi.org/10.64898/2026.12.16.26370632 (17) Adhya, A.; Banerjee, N.; Chatterjee, P. Context-Aware Hematological Intelligence: I. Utility and Discordance of Iron Biomarkers in Anemia. medRxiv 2026. https://doi.org/10.64898/2026.12.16.26370629

