## Supplementary Word File containing the supporting information, including protocols, algorithms, methods, figures, and tables. for "Context-Aware Hematological Intelligence: III. Biological Signal and Dataset Integrity Bound the Discrimination of Thalassemia from Routine Blood Counts"

------------------

^*^Corresponding author

Email:

Aakash Adhya: [aakash@omnihemei.com](mailto:aakash@omnihemei.com)

Nilotpal Banerjee: <nilotpalaiimsk@gmail.com>

Prathit Chatterjee: [prathit.chatterjee@ihub-data.iiit.ac.in](mailto:prathit.chatterjee@ihub-data.iiit.ac.in), [prathit@omnihemei.com](mailto:prathit@omnihemei.com)

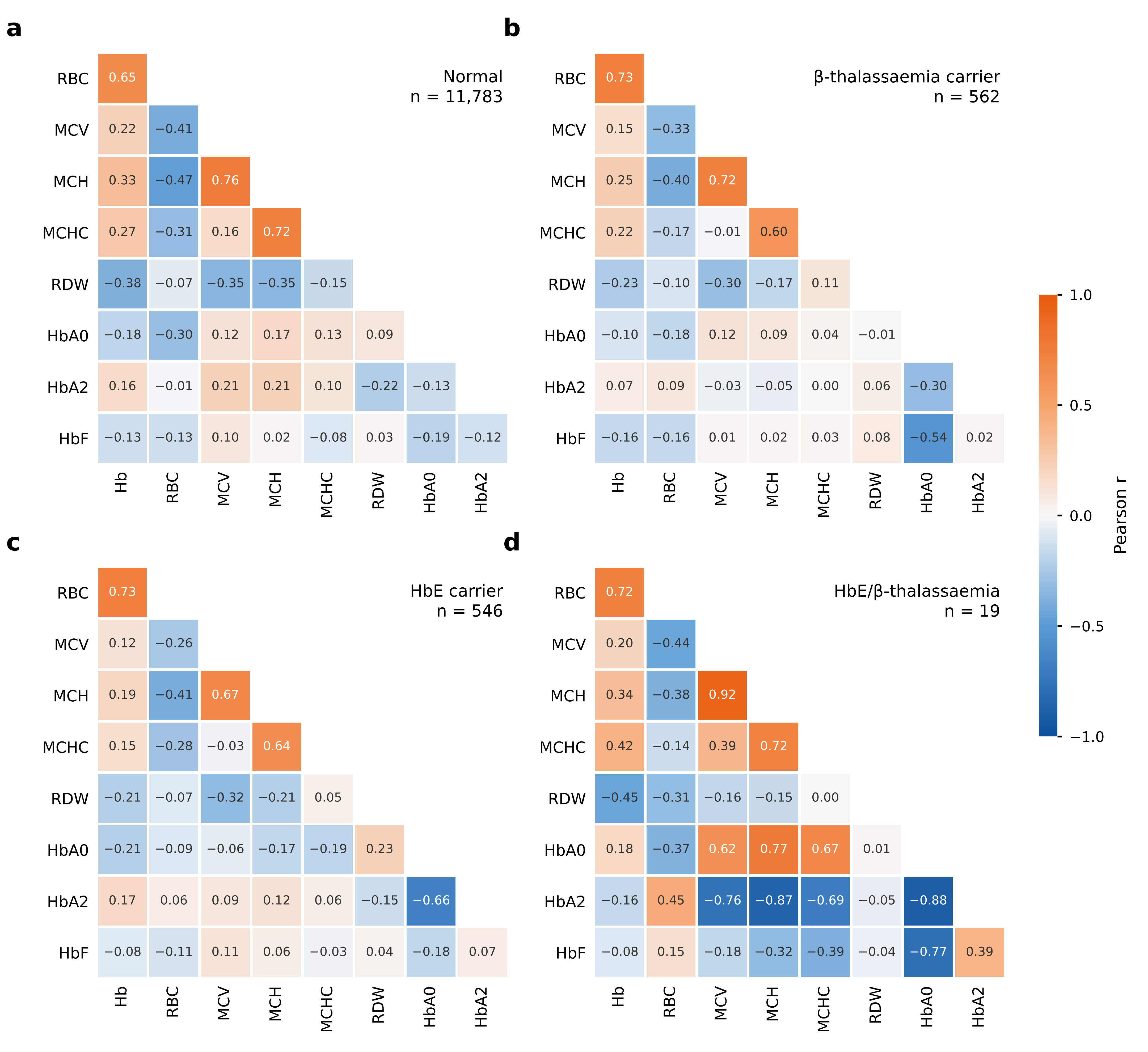

**Figure S1. Correlation structure in the West Bengal cohort.** Pearson correlation matrices of CBC parameters and hemoglobin fractions in **a**. normal individuals (after harmonization of label variants), **b**. β-thalassemia carriers, **c**. HbE carriers and **d**. HbE/β-thalassemia.
